# A compact CGM foundation model for short-term and next-day glucose forecasting and complication screening, benchmarked against simple personal rules and zero-shot time-series models

**DOI:** 10.64898/2026.12.26.26371491

**Authors:** Xuyang Zhao, Katsuyuki Chida, Atsushi Masuyama, Yuka Kobayashi, Kosuke Iwasa, Kotaro Fujino, Shohei Tokunaga, Eiryo Kawakami

## Abstract

Continuous glucose monitoring (CGM) foundation models are rarely compared with simple rules a person could apply to their own data, or at every forecast horizon. We pretrained CGFM (CGM foundation model), a 0.73-million-parameter generative model, only to forecast the next 24 h, on 37,177 days of FreeStyle Libre 2 recordings from 3,389 people in Fukui, Japan. In 315 held-out persons, CGFM was more accurate than every personal rule at all horizons from 15 min to 24 h, and than the zero-shot time-series models Chronos-2 and TimesFM-2.5 at 95 of 96 horizons (mean absolute error 11.90 versus 12.43 and 12.45 mg/dL). In 45 US adults with normal glucose tolerance, prediabetes or type 2 diabetes, however, CGFM was less accurate than Chronos-2 (18.60 versus 17.63 mg/dL) and beat the best personal rule only from 1.75 to 5.25 h ahead. Combining CGFM with two personal rules, with online weights that need no external data, reduced this error to 17.79 mg/dL, on par with Chronos-2. The gap was largest in participants with low mean glucose and within the first hour after hyperglycemic readings. As 98% of the pretraining population had a glucose management indicator below 6.5%, we tested a log-glucose representation and oversampling of hyperglycemic windows, but neither closed the gap. Sampled next days predicted the daily SD, CV and time in, above and below range with 15–27% lower error than repeating the previous day in Japan, and the SD and CV with 21% lower error in the US cohort. Frozen embeddings detected micro- and macrovascular complications in a Chinese cohort better than standard CGM metrics (AUROC 0.77 and 0.81 versus 0.63 and 0.71). Horizon-resolved comparison with personal rules shows where a CGM-specific model adds value and where its pretraining population limits it.

## 1 Introduction

Continuous glucose monitoring (CGM) records interstitial glucose every 5 to 15 minutes and is increasingly worn by people without diabetes as well as by people with type 1 and type 2 diabetes. Clinical use of CGM rests on daily summary metrics such as mean glucose, the glucose management indicator (GMI), glycemic variability and time in, above and below range [1, 2]. Two further uses would make CGM more actionable: forecasting glucose hours ahead, which matches the time scale of decisions about meals, activity and medication, and extracting information about long-term risk that summary metrics do not capture.

Foundation models pretrained on large unlabelled CGM collections have been proposed for both uses. GluFormer was pretrained autoregressively on more than 10 million measurements and its representations predicted clinical outcomes across many cohorts [3]. CGMformer learned representations for diabetes and complication screening [4], CGM-LSM targeted short-term forecasting in people with diabetes [5], and GlucoFM combined joint-embedding predictive objectives with a slow/fast decomposition of the signal [6]. In parallel, general-purpose time-series foundation models such as Chronos-2 and TimesFM forecast any series zero-shot [7–9].

Two comparisons are usually missing from these evaluations. First, learned models are rarely compared with training-free rules that a person could compute from their own recent data, such as an autoregression fitted to the last week or the average glucose at the same clock time on previous days. Such rules are strong at particular horizons and set the bar a learned model must clear to be worth deploying. Second, accuracy is usually reported at a few horizons or averaged over horizons, which hides where each method is useful. A third question, how far a domain-specific model transfers to a population different from its pretraining data, is central for CGM because glucose dynamics differ between people with and without diabetes [10], and CGM metrics differ between sensors [11] and between countries [12].

Here we pretrained a compact generative model, CGFM (CGM foundation model), with a single objective, forecasting the next 24 h from any time of day, on a large Japanese cohort recorded with FreeStyle Libre 2 sensors. We evaluated it at every 15-min horizon against personal rules, a ridge regression trained on the same data and two zero-shot time-series foundation models, in held-out persons and in an external US cohort. We then combined it with personal rules using weights that need no external data, examined next-day metrics computed from sampled trajectories, and tested whether its frozen embeddings carry information about diabetes type, complications and incident diabetes in two further external cohorts. We also analysed where the model failed externally and tested two remedies.

## 2 Results

### 2.1 A compact model pretrained only to forecast

The pretraining data comprised FreeStyle Libre 2 recordings of 3,389 people in Fukui, Japan (Japan-Fukui; 37,177 days), collected between April 2025 and March 2026. People were split once into 2,745 for training, 305 for validation and 339 held out for testing; the same split was used for every model in this study (Figure 1A). The population was mainly normoglycemic: based on each person’s mean glucose, 57 of the 2,745 training persons (2.1%) had a GMI of 6.5% or higher and 1,939 (70.6%) between 5.7% and 6.4%. Without retraining, the model was evaluated in three external cohorts: CGMacros, 45 adults in the USA with normal glucose tolerance, prediabetes or type 2 diabetes, for forecasting [13]; the Shanghai T1DM/T2DM datasets, 112 patients in China, for discriminating type 1 from type 2 diabetes and for detecting complications [14]; and the Colás cohort, 208 adults at risk in Spain, for incident type 2 diabetes [15].

**Figure 1:**
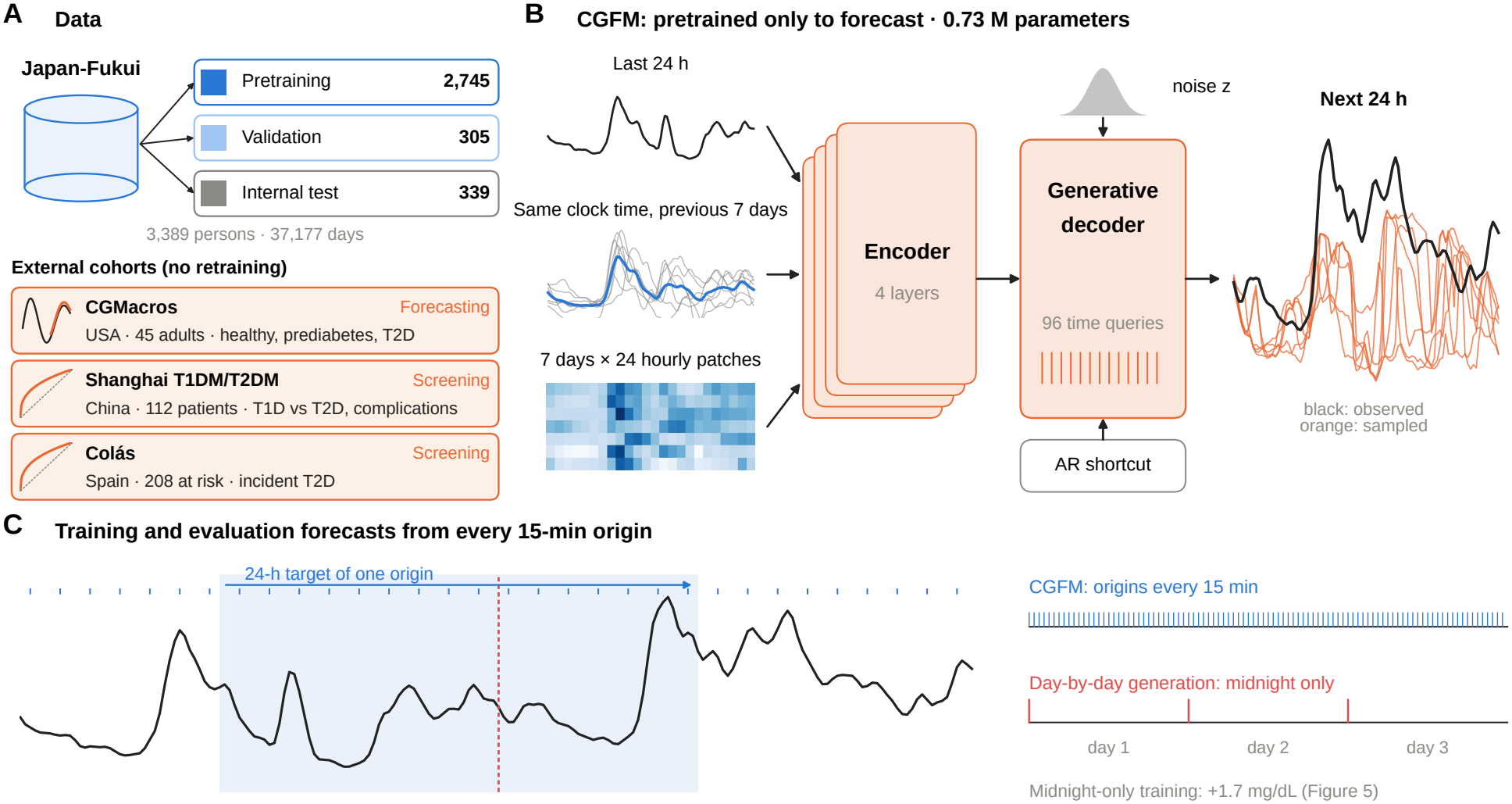
Study design and model. (A) Japan-Fukui persons were split once into pretraining, validation and internal test sets; three external cohorts were used without retraining. (B) CGFM reads the last 24 h, the glucose at the same clock time on the previous 7 days and 7 days of hourly patches; a generative decoder with an autoregressive shortcut samples trajectories for the next 24 h. (C) Training and evaluation used forecast origins at every 15-min step rather than only at midnight.

CGFM reads three inputs at 15-min resolution: the last 24 h of glucose with the time of day, the glucose at the same clock time on each of the previous 7 days (personal profile), and the previous 7 days summarised as 168 hourly patches (Figure 1B). A four-layer transformer encoder feeds a generative decoder that predicts the next 96 values through 96 time-of-day queries, starts from a short autoregressive shortcut and receives noise inputs, so that it samples many plausible next days rather than a single curve. The model has 734,050 parameters. Training windows started at every 15-min step of the recordings rather than only at midnight (Figure 1C).

### 2.2 Where CGFM outperforms simple rules and zero-shot time-series models

We compared CGFM at every horizon from 15 min to 24 h with training-free, person-specific rules, which use only the person’s own recent data and no population-level training (the last value, the previous day, the mean of the previous 7 days at the same clock time [7-day profile], and an autoregressive model of order 8 fitted to the person’s previous 7 days [AR(8)]), with a ridge regression trained on the Japan-Fukui training persons, and with two zero-shot time-series foundation models, Chronos-2 and TimesFM-2.5, given the same 7 days of glucose (Figure 2; examples in Figure 2A). The best training-free rule changed with the horizon: AR(8) was best up to 1.25 h in Japan-Fukui and 1.75 h in CGMacros, and the 7-day profile beyond.

**Figure 2:**
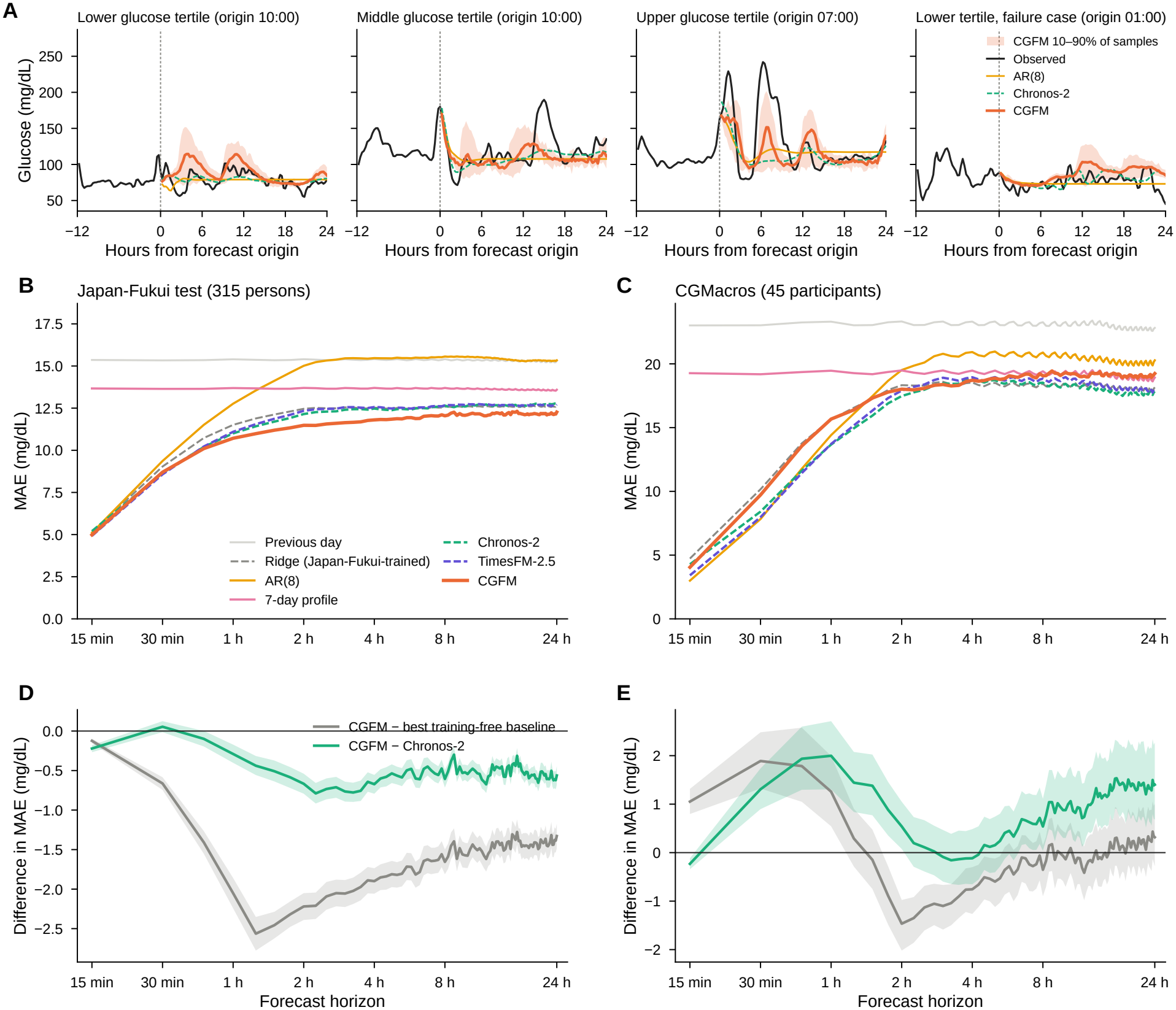
Horizon map of forecast accuracy. (A) Example forecasts from CGMacros participants in the lower, middle and upper tertiles of mean glucose, and a failure case. (B, C) MAE at each horizon in the Japan-Fukui test persons (B) and in CGMacros (C). (D, E) Difference in MAE between CGFM and the best training-free rule at each horizon, and between CGFM and Chronos-2, with 95% person-level bootstrap CIs; negative values favour CGFM.

In the 315 held-out Japan-Fukui persons with evaluable forecast origins (51,999 origins), CGFM was significantly more accurate than the best training-free rule at every horizon from 15 min to 24 h (Figure 2D). The largest difference was at 75 min, −2.56 mg/dL (95% CI −2.78 to −2.35) relative to AR(8), with lower error in 91% of persons. CGFM was more accurate than Chronos-2 at 95 of the 96 horizons, the exception being 30 min (+0.05, −0.01 to 0.12); at 2 h the difference was −0.67 mg/dL (−0.79 to −0.54), with lower error in 80% of persons. Averaged over all 96 horizons, the mean absolute error (MAE) was 11.90 mg/dL (11.45 to 12.33) for CGFM, 12.43 for Chronos-2, 12.45 for TimesFM-2.5, 12.41 for the Japan-Fukui-trained ridge, 13.63 for the 7-day profile and 15.13 for AR(8).

In the external US cohort, the picture was different (Figure 2C and E). AR(8) was more accurate than CGFM for the first hour (15 min: 3.00 versus 4.05 mg/dL), and CGFM was significantly more accurate than the best training-free rule only at 15 horizons between 1.75 and 5.25 h. The largest difference was at 2 h (18.02 versus 19.48 mg/dL; −1.47, −2.02 to −0.98), with lower error in 82% of participants. Chronos-2 was more accurate than CGFM from 30 min to 2 h (1 h: +2.00 mg/dL, 1.31 to 2.71) and from 6.5 to 24 h (24 h: +1.40, 0.68 to 2.27). Between 2.25 and 6.25 h the two did not differ significantly, and CGFM was more accurate only at 15 min. Over all horizons the MAE was 18.60 mg/dL for CGFM, 17.63 for Chronos-2, 17.95 for TimesFM-2.5 and 17.90 for the Japan-Fukui-trained ridge. CGFM was less accurate than Chronos-2 by 0.97 mg/dL (0.46 to 1.61), than TimesFM-2.5 by 0.66 (0.11 to 1.33) and than the ridge by 0.70 (0.36 to 1.10).

### 2.3 Where the external gap arises

To locate the external gap, we stratified the errors by each person’s GMI, computed from their own recording, and by the glucose value at the forecast origin (Table S1). In CGMacros, the gap relative to Chronos-2 was largest in the 19 participants with a GMI below 5.7% (+1.40 mg/dL, 0.45 to 2.96) and at origins below 70 mg/dL (+3.35, −0.33 to 6.76), and smaller in the 18 participants with a GMI between 5.7 and 6.4% (+0.63, 0.17 to 1.12) and in the 8 participants with a GMI of 6.5% or higher (+0.74, −0.27 to 1.91). For participants with low mean glucose, long-horizon forecasts were biased upward towards the mean of the pretraining population (106.6 mg/dL). Per-person level normalisation lowered the overall CGMacros error by 0.33 mg/dL and the error of participants with a GMI below 5.7% from 12.77 to 11.73 mg/dL (Chronos-2, 11.37), but raised the error of participants with a GMI of 6.5% or higher from 32.18 to 33.03 mg/dL. After hyperglycemic readings, CGFM was least accurate within the first hour: at origins of 250 mg/dL or higher, its 0–1 h MAE was 30.8 mg/dL compared with 19.5 mg/dL for Chronos-2. In the Japan-Fukui test persons, CGFM was more accurate than Chronos-2 in every stratum with enough data, but only one test person had a GMI of 6.5% or higher, so the Japanese data could not test transfer to hyperglycemia.

We tested two remedies, each trained with the same split, seed and schedule and selected on the Japan-Fukui validation set only (Table S2). Representing glucose on a log scale inside the model, which compresses hyperglycemic values, did not change the Japan-Fukui error (12.13 versus 12.12 mg/dL for the same seed) and increased the CGMacros error (19.03 versus 18.63). Oversampling training windows with at least 10% of their span above 180 mg/dL, from 2.9% to 19% of training windows, slightly improved forecasts for the CGMacros participants with a GMI below 5.7% but increased the error in participants with a GMI of 6.5% or higher from 31.8 to 36.4 mg/dL. Combining both changes gave similar results. Hyperglycemic windows in the pretraining data come mostly from transient excursions of normoglycemic people, which may teach dynamics that differ from sustained hyperglycemia in diabetes.

### 2.4 Combining CGFM with simple personal rules

These method classes had complementary strengths, AR(8) being best within the first hour and CGFM at longer horizons. We therefore combined CGFM with AR(8) and the 7-day profile, both fitted to the person’s own recent data and requiring no population-level training data or third-party model. For each person and horizon, the weights were chosen from the errors of that person’s earlier forecasts whose targets had already been observed, combined with a prior fitted on the Japan-Fukui validation persons only. The prior favoured weights that also performed well in the 25% of validation persons with the largest errors, making the weights less dependent on the population used to fit them (Methods).

On average the combination gave about 30% of the weight to AR(8) at 15 min and 80–86% to CGFM from 1 h onwards in Japan-Fukui (Figure 3E). In CGMacros the weights moved towards the personal rules without retraining: AR(8) received 58% of the weight at 15 min, and the mean CGFM weight at 24 h was 62%, compared with 82% in Japan-Fukui (Figure 3F).

**Figure 3:**
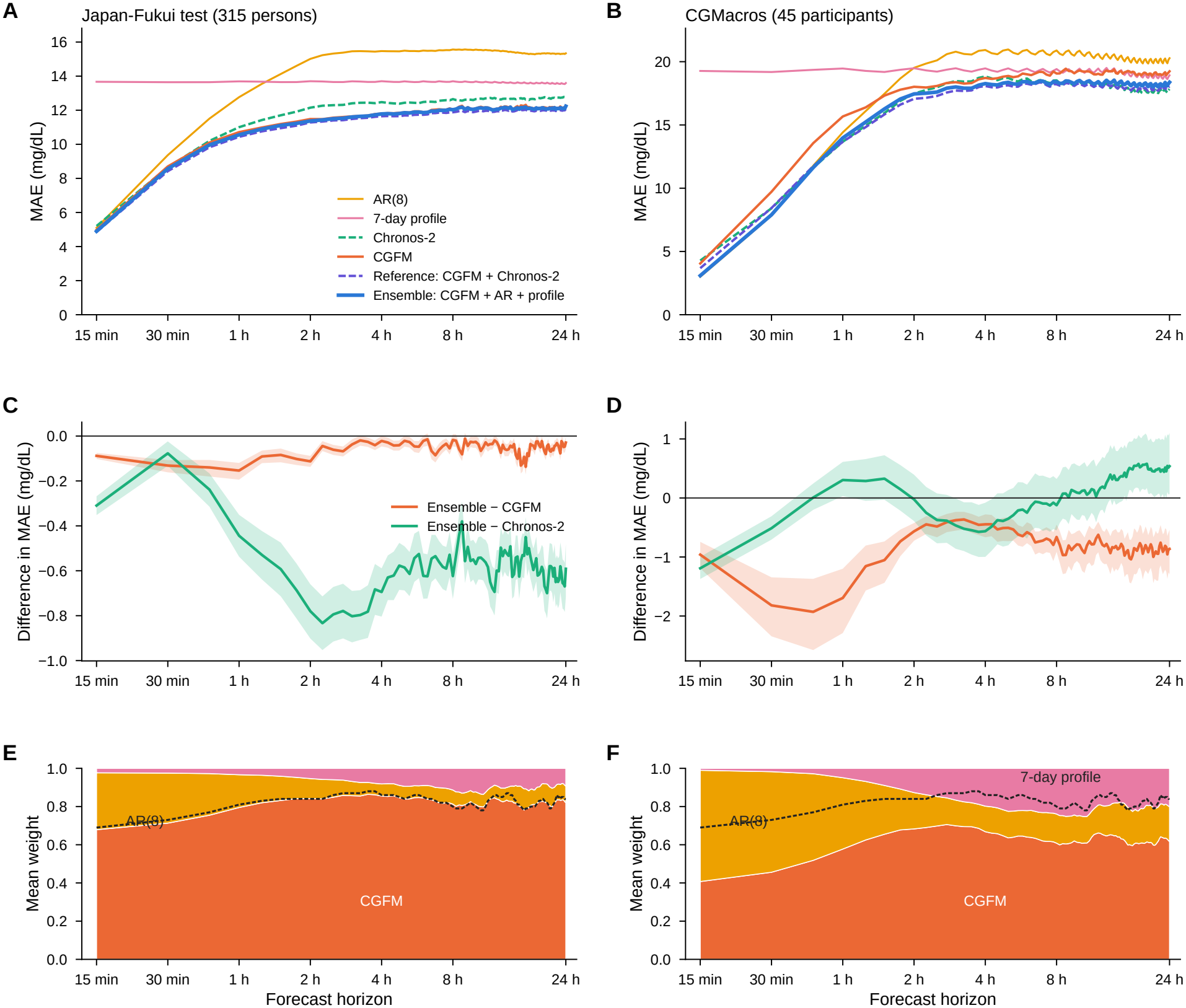
Combination of CGFM with simple personal rules. (A, B) MAE at each horizon of the combination of CGFM, AR(8) and the 7-day profile with online weights, its members, Chronos-2 and the reference combination of CGFM with Chronos-2. (C, D) Difference in MAE between the combination and CGFM, and between the combination and Chronos-2, with 95% CIs. (E, F) Mean online weights by horizon; the dashed line shows the CGFM weight of the validation prior.

In the held-out Japan-Fukui persons the combination had an all-horizon MAE of 11.84 mg/dL (Figure 3A). It was slightly more accurate than CGFM alone (−0.05 mg/dL, −0.08 to −0.03), significantly so at 83 of the 96 horizons and never worse, and more accurate than Chronos-2 at all 96 horizons (−0.59, −0.67 to −0.50; lower error in 82% of persons; Figure 3C). In CGMacros the combination had an MAE of 17.79 mg/dL (Figure 3B). It was more accurate than CGFM alone at all 96 horizons (−0.81, −1.10 to −0.59; lower error in 93% of participants) and on par with Chronos-2 overall (+0.16, −0.19 to 0.61), being significantly better at 8 horizons (15 and 30 min, 3 to 4.25 h) and worse at 32 (1 h and most horizons beyond 15.5 h; Figure 3D).

Combining CGFM with Chronos-2 in the same way gave 11.71 and 17.54 mg/dL, 0.14 and 0.25 mg/dL lower than with the two personal rules. Weights fitted on the CGMacros test data themselves gave 17.55 mg/dL, so the online weights recovered nearly all of what a fixed weighting of these members could achieve in the new population.

### 2.5 Next-day glycemic profile from sampled trajectories

Forecasts issued at midnight describe the next day. We computed daily CGM metrics on each of 16 sampled trajectories per seed and averaged them (Figure 4A): mean glucose, GMI, SD, coefficient of variation (CV), and time in range (TIR, 70–180 mg/dL), above range (TAR, >180 mg/dL) and below range (TBR, <70 mg/dL). The analysis used 524 days from 216 Japan-Fukui test persons and 343 days from the 45 CGMacros participants, and compared CGFM with repeating the previous day, with the mean of the earlier days and with Base, a simplified CGFM with a deterministic decoder and none of the additional components (Section 2.6), which outputs a single smooth curve.

**Figure 4:**
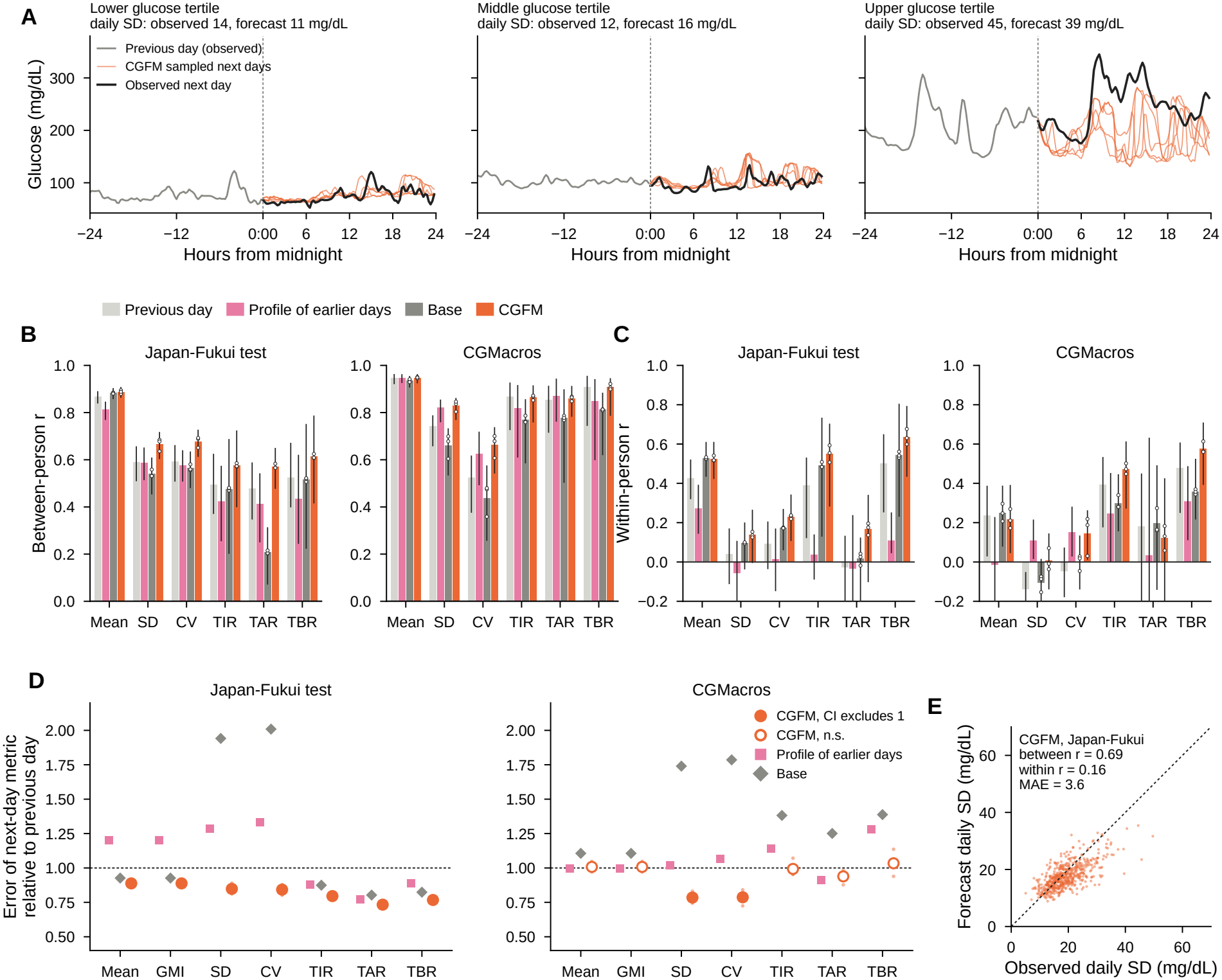
Next-day metrics from sampled trajectories. (A) Examples of the previous day, sampled next days and the observed next day. (B) Between-person and (C) within-person correlation between predicted and observed daily metrics, with 95% CIs; dots show seeds. (D) Error of each next-day metric relative to repeating the previous day; filled markers, CI excludes 1. (E) Predicted versus observed daily SD in the Japan-Fukui test persons.

In the Japan-Fukui persons, CGFM predicted all seven daily metrics with lower error than repeating the previous day (Figure 4D). The error was 27% lower for TAR (0.9 versus 1.2 percentage points of the day), 23% lower for TBR (1.0 versus 1.4), 20% lower for TIR (1.9 versus 2.4), 15–16% lower for SD (3.8 versus 4.4 mg/dL) and CV (3.4 versus 4.0%), and 11% lower for mean glucose (3.6 versus 4.1 mg/dL) and GMI; the 95% CIs of all seven differences excluded zero. In CGMacros, the error was 21% lower for SD (5.7 versus 7.3 mg/dL) and CV (4.9 versus 6.2%) and did not differ from repeating the previous day for mean glucose, GMI, TIR, TAR and TBR. Base had errors for SD and CV about twice those of the previous day in both cohorts (SD 8.6 and 12.6 mg/dL): a single smooth forecast cannot reproduce daily variability, whereas sampled trajectories can.

Across all days, the correlation between predicted and observed daily SD (Figure 4B and E) was 0.67 for CGFM, 0.59 for the previous day and 0.54 for Base in Japan-Fukui, and 0.83, 0.74 and 0.66 in CGMacros. These between-person correlations are dominated by stable differences between people, so we also removed each person’s own mean before correlating (within-person *r*; Figure 4C). In Japan-Fukui, within-person *r* was 0.55 for TIR (previous day 0.39) and 0.64 for TBR (0.50), but only 0.14 (−0.01 to 0.27) for the daily SD (previous day 0.04). In CGMacros, within-person *r* for the daily SD was close to zero (0.01, −0.14 to 0.15), whereas for TIR it was 0.47 and for TBR 0.58, compared with 0.39 and 0.48 for the previous day. CGFM thus accurately identifies who will have a variable or a stable day and anticipates day-to-day changes in time in range, but it anticipates little of whether a given person’s next day will be more variable than usual.

The sampled trajectories were generated with noise that varied smoothly over each hour. Compared with noise drawn independently at every 15-min step, as used during training, this reduced the mean absolute 15-min change of single trajectories from 10.4 to 4.3 mg/dL in Japan-Fukui (observed 6.1) and from 15.3 to 5.8 mg/dL in CGMacros (observed 5.8), without changing the point forecasts (Figure S1). The daily SD of the trajectories was then slightly lower (0.92 of the observed value in Japan-Fukui, compared with 0.94 with independent noise), and the error of the predicted daily SD changed by about 0.1 mg/dL.

### 2.6 Components that determine forecasting performance

We trained a full configuration, which also included a joint-embedding predictive (JEPA) auxiliary loss [16], and removed each component in turn, keeping data, split, number of updates and early stopping identical (Figure 5; values are averages of single-seed MAEs over all horizons). The full configuration, CGFM (the full configuration without the JEPA loss) and Base were each trained with three seeds, and the seed-to-seed SD of the full configuration was 0.08 mg/dL in Japan-Fukui and 0.27 mg/dL in CGMacros.

**Figure 5:**
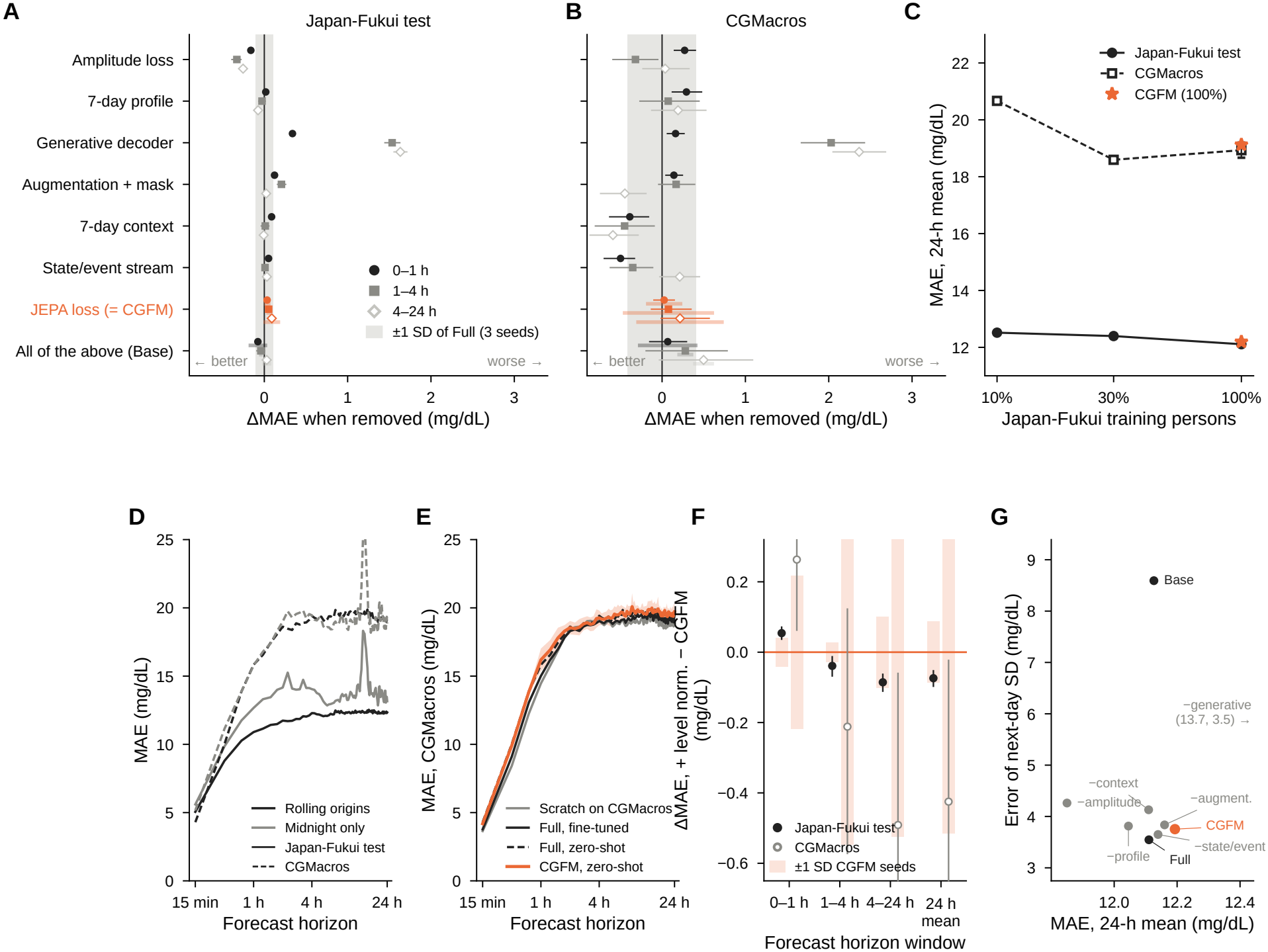
Components that determine forecasting performance. (A, B) Change in MAE when each component is removed from the full configuration, by horizon window, with 95% CIs; grey band, ±1 SD of the full configuration over three seeds. (C) MAE versus the fraction of Japan-Fukui training persons. (D) Training on all origins versus midnight origins only. (E) CGMacros: zero-shot CGFM and the full configuration, fine-tuning on CGMacros and training on CGMacros only (five-fold cross-validation by participant). (F) Effect of per-person level normalisation. (G) Point accuracy versus the error of the predicted next-day SD.

Three choices had large effects. Removing the generative decoder increased the error by 1.57 mg/dL in Japan-Fukui and 2.23 mg/dL in CGMacros. Training only on forecasts issued at midnight, as in day-by-day generation, increased the Japan-Fukui error by 1.72 mg/dL (1.21 within the first hour); in CGMacros the increase was 0.22 mg/dL overall and 0.48 within the first hour. Using 10% of the training persons increased the error by 0.41 and 1.73 mg/dL, and 30% by 0.29 mg/dL in Japan-Fukui, with no loss in CGMacros (Figure 5C).

Other components had small or opposing effects. Removing all components at once (Base) did not change the all-horizon MAE in either cohort (+0.02 and +0.45 mg/dL, both non-significant), presumably because the generative decoder mainly compensates for the amplitude-preserving loss, which forces a deterministic decoder to produce unrealistically variable curves and which Base also lacks. Removing the amplitude-preserving loss lowered the MAE (−0.26 and 0.00 mg/dL) but increased the error of the next-day SD from 3.5 to 4.3 mg/dL (Figure 5G); this loss trades point accuracy for realistic variability. The 7-day profile, the 7-day context, CGM-aware augmentation, the slow/fast input streams and the JEPA loss each changed the Japan-Fukui MAE by less than 0.1 mg/dL; in CGMacros, removing the 7-day context or augmentation lowered the error by 0.56 and 0.34 mg/dL. Per-person level normalisation lowered the CGMacros error of CGFM by 0.42 mg/dL (−0.98 to −0.02) but removed information used for classification (below). Training the same architecture only on CGMacros, with five-fold cross-validation by participant, gave 18.47 mg/dL, not worse than zero-shot CGFM (−0.65, −1.40 to 0.10; −1.33 within the first hour), and fine-tuning CGFM on CGMacros did not significantly improve it (−0.41, −0.94 to 0.19; Figure 5E).

### 2.7 Transfer of frozen embeddings to diabetes and complication screening

We averaged the frozen day embeddings of CGFM (the mean of the 96 encoder outputs of a day, 128 dimensions) per person and evaluated them with a logistic-regression probe and patient-level five-fold cross-validation repeated 10 times (Figure 6A). In the Shanghai cohort, the embeddings identified microvascular complications with an area under the receiver operating characteristic curve (AUROC) of 0.770 (95% CI 0.687–0.847), compared with 0.627 (0.521–0.730) for 11 standard CGM metrics computed on the same days (difference +0.143, 0.043 to 0.244, *p* = 0.002). For macrovascular complications the AUROC was 0.814 (0.738–0.879), compared with 0.713 (0.613–0.808; difference +0.101, 0.016 to 0.187, *p* = 0.017). Adding the standard metrics to the embeddings changed these values by less than 0.01. For type 1 versus type 2 diabetes and for incident type 2 diabetes in the Colás cohort (17 cases), the standard metrics were as good as or better (0.869 versus 0.844, and 0.749 versus 0.681; both non-significant). Fourteen interpretable summaries of the sampled next days gave 0.855 and 0.697 for these two tasks, close to the standard metrics, but only 0.648 and 0.702 for the two complication tasks.

**Figure 6:**
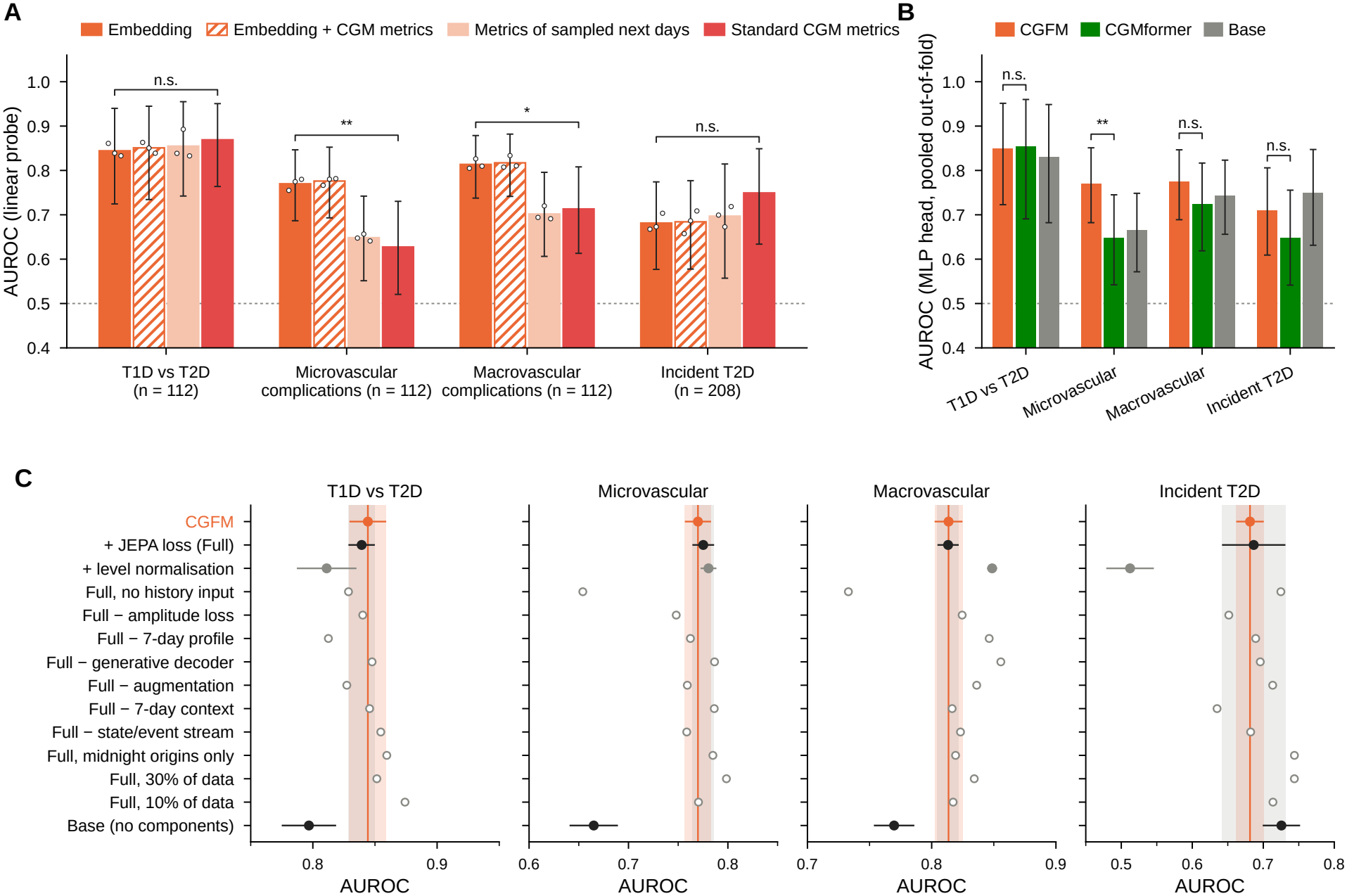
Transfer of frozen embeddings. (A) AUROC of a linear probe on CGFM embeddings, embeddings with standard CGM metrics, summaries of sampled next days and standard CGM metrics alone, with 95% CIs; dots show seeds. ** *p <* 0.01, * *p <* 0.05 (embedding versus standard metrics). (B) Multilayer-perceptron protocol: CGFM, CGMformer and Base. (C) Linear-probe AUROC of training variants; band, CGFM seed range.

With a multilayer-perceptron readout (Methods), CGFM embeddings exceeded those of CGMformer [4] with its published weights for microvascular complications (0.770 versus 0.647, *p* = 0.007), whereas the differences for macrovascular complications (0.775 versus 0.723, *p* = 0.21) and the other tasks were not significant (Figure 6B). Among training choices (Figure 6C), Base lowered the microvascular AUROC to 0.665, the JEPA loss changed it by less than 0.01, and per-person level normalisation lowered the AUROC for incident type 2 diabetes to 0.512, indicating that this task depends on the absolute glucose level carried by the embeddings.

## 3 Discussion

We pretrained a compact CGM model with a single objective, forecasting the next 24 h from any point in time, and evaluated it at every horizon from 15 min to 24 h against the simple rules a person could apply to their own data and against general-purpose time-series foundation models. In held-out persons from its pretraining population, CGFM was more accurate than every training-free rule at all horizons and than Chronos-2 and TimesFM-2.5 at nearly all horizons, with about 1/160 of the parameters of Chronos-2. In an external US cohort that included people with prediabetes and type 2 diabetes, however, it was less accurate overall than Chronos-2 and than a linear model trained on the same Japanese data, and it beat the simple rules only between about 2 and 5 h ahead. Combined with two personal rules, it matched Chronos-2 externally without any external data. The same model produced next-day trajectories whose daily metrics were closer to the observed day than repeating the previous day, and embeddings that identified diabetic complications better than standard CGM metrics.

Reporting accuracy as a function of the horizon changed the interpretation of every comparison. A person-specific autoregression fitted to the last week was the most accurate method within the first hour externally, and the person’s own average day was a strong competitor over the full day; a single error averaged over horizons, or a comparison restricted to learned models [17], would have hidden both observations. We suggest that forecasting studies report a horizon map against training-free rules, so that the horizons at which a learned model is worth using, and those at which a simpler rule suffices, are explicit.

The comparison with zero-shot models shows both the value and the limits of domain-specific pretraining. Within the Japanese population, a model with fewer than a million parameters was more accurate than models two orders of magnitude larger that had been trained on diverse time series. Externally, the advantage disappeared. Our stratified analysis points to the composition of the pretraining population: 98% of the pretraining persons had a GMI below 6.5%, forecasts for participants with low mean glucose were drawn towards the pretraining mean, and forecasts after hyperglycemic readings were poor within the first hour. Changing the representation of glucose or oversampling hyperglycemic windows of the pretraining data did not help, and oversampling hurt participants with a GMI of 6.5% or higher, suggesting that the dynamics of sustained hyperglycemia cannot be learned from transient excursions of normoglycemic people. That a ridge regression trained on the same data also outperformed CGFM externally indicates that the limitation lies partly in what the flexible model learned from this population rather than in the information available. Including recordings from people with diabetes, and from other sensors and countries, in pretraining is the most direct remedy.

Combining CGFM with two personal rules provided a practical way to use the complementary strengths of the methods. Because AR(8) and the 7-day profile are fitted to each person’s own recent data at the time of the forecast, the combination requires no additional training data and no third-party model. Weighting the members by each person’s past errors, with a prior that protects the worst-served validation persons, allowed the weights to move towards the personal rules in the external cohort, and the combination then matched Chronos-2 overall. In the pretraining population, by contrast, the gain over CGFM alone was small (0.05 mg/dL), because CGFM was already the best member at nearly every horizon. Weights fitted on the external cohort itself would have added little, so the online weighting transferred well; the remaining external gap reflects the members rather than the weights.

For the next day, sampled trajectories reproduced the daily metrics that guide clinical decisions [1] more accurately than repeating the previous day in the Japanese cohort, and SD and CV also externally. Separating between-person and within-person accuracy was essential for interpreting these results. High correlations of next-day metrics across all days mainly reflect stable differences between people; within a person, CGFM anticipated day-to-day changes in TIR and TBR in both cohorts, but changes in the daily SD only weakly. Next-day metrics should therefore be reported with within-person measures when the aim is to anticipate a particular day. The comparison with Base, whose single smooth forecast had twice the error of the daily SD, shows that generative sampling is required for these metrics, and generating samples with noise that varies smoothly over each hour removed unrealistic 15-min fluctuations without retraining.

The ablations indicate which design choices deserve attention. The generative decoder, the amount of pretraining data and forecasting from every time of day rather than only from midnight changed the error by 0.3 to 2 mg/dL, more than the architectural additions. Representation-learning components inspired by recent work [6], including a JEPA objective and a slow/fast decomposition of the input, did not improve forecasting. Externally, training on the target cohort alone was as good as zero-shot use of the pretrained model, so in this setting pretraining on a large cohort from a different population did not substitute for data from the target population.

Although the model was not trained for classification, its embeddings identified micro- and macrovascular complications in an independent Chinese cohort better than standard CGM metrics, and better than CGMformer for microvascular complications. This suggests that forecasting the next day requires representing aspects of glucose dynamics that relate to vascular damage and are not captured by summary metrics, and that this information transfers across populations better than forecasting accuracy itself. For type 1 versus type 2 diabetes and for incident type 2 diabetes, standard metrics were as good as or better, and removing the absolute glucose level from the embeddings abolished the prediction of incident type 2 diabetes, consistent with these tasks depending mainly on overall glycemic burden. With 12 people with type 1 diabetes and 17 incident cases, these cohorts can detect only large differences.

### Limitations

The pretraining cohort was mainly normoglycemic and recorded with a single sensor type in one region of Japan, and only one test person had a GMI of 6.5% or higher; forecasting performance in people with diabetes is therefore supported only by the external cohort of 45 participants, in which CGFM did not outperform zero-shot models. Diabetes diagnoses, glucose-lowering medication and laboratory HbA1c were not collected for the Japan-Fukui participants, so glycemic strata were defined by CGM-derived GMI, which is not a diagnostic measure. The two remedies for hyperglycemia were each trained with one seed. The external forecasting cohort comprised 45 participants with about 10 days each, which limits both the precision of the comparisons and the number of past forecasts available to the online weights. All data were analysed at 15-min resolution, so performance on 5-min CGM is untested, and the model used glucose only, without meals, insulin or activity. The classification cohorts were small, and CGMformer was compared only with the multilayer-perceptron protocol, using its published weights on interpolated 15-min input, which differs from its pretraining resolution. Significance was assessed horizon by horizon without correction for multiple comparisons, although we also report the all-horizon difference with its own confidence interval. We are collecting recordings from people with diabetes to extend pretraining beyond the present population.

### Potential applications

For people who wear CGM, forecasts about 1.5 to 4 h ahead, combined with their own autoregression for the first hour, match the time scale of decisions about meals, physical activity and hypoglycemia before sleep; because the model is small and the combination uses no third-party model, it could run on a mobile device. Sampled next days could help anticipate time out of range in the coming day, and embeddings from routine CGM wear could help prioritise people for retinal, renal or cardiovascular examinations, as a triage aid rather than a diagnosis. Each use requires prospective validation in the intended population and sensor type, and the present results argue for including people with diabetes in pretraining before such use.

## 4 Methods

### 4.1 Cohorts

#### Japan-Fukui

Adults aged 18 years or older living in Fukui Prefecture, Japan, who enrolled in a regional digital health monitoring program took part in a prospective observational study and wore FreeStyle Libre 2 sensors (Abbott Diabetes Care) on the upper arm for planned 14-day periods in daily life. Participation was not restricted by diabetes diagnosis or glucose-lowering treatment, and diagnoses and medication were not systematically collected. The study was conducted in accordance with the Declaration of Helsinki and the Ethical Guidelines for Medical and Biological Research Involving Human Subjects in Japan, and was approved by the Ethics Committee of The PHAGE Inc., which includes external members (approval number R6-05, initially approved on 30 March 2025; committee ID 23000166). All participants provided electronic informed consent through the smartphone application before enrolment, which covered the research use of their de-identified data, including the development of glucose prediction models and the publication of the results. To stay within the scope of the approval, we used readings recorded between 7 April 2025 and 31 March 2026, restricted to the Fukui cohort, and excluded older recordings without complete participant information. The extract contained 4,395,097 readings from 3,841 persons (first reading 25 April 2025). Of the 3,389 persons retained after preprocessing, 1,950 of the 3,366 with recorded sex (57.9%) were women, and the median age at the first reading was 46 years (interquartile range 35–54; *n* = 3, 354).

#### CGMacros

45 adults in the USA (15 with normal glucose tolerance, 16 with prediabetes, 14 with type 2 diabetes) wore two CGM sensors for about 10 days under free-living conditions [13]. We used the FreeStyle Libre Pro recordings.

#### Shanghai T1DM/T2DM

112 patients with type 1 (*n* = 12) or type 2 diabetes (*n* = 100) in Shanghai, China [14]. Microvascular complications were recorded in 34 and macrovascular complications in 43.

#### Colás

208 adults at risk of type 2 diabetes in Spain, followed for incident type 2 diabetes (17 cases) [15].

Labels for the external cohorts were taken from the clinical tables distributed with each dataset. The external datasets are publicly available and de-identified.

### 4.2 Data preprocessing

#### Japan-Fukui

Readings were sorted by person and time. A gap longer than 60 min started a new segment, segments with fewer than 192 readings (2 days) were discarded, gaps of 20 to 60 min were filled by linear interpolation on the 15-min grid, and times were kept in Japan Standard Time. The result contained 5,597 segments from 3,389 persons with 3,568,957 values at 15-min resolution (37,177 days). Persons were split into ten folds with a fixed seed; one fold (339 persons) formed the test set and 10% of the remaining persons (305) the validation set, leaving 2,745 for training. Glucose was z-scored with the training mean and SD (106.6 and 24.6 mg/dL).

#### CGMacros

Gaps of up to 30 min were interpolated and exact 15-min points were sampled. **Shanghai.** Recordings (15-min readings) were processed as in the original CGMformer comparison: gaps of up to 60 min were interpolated on a regular 15-min grid, recordings were started at the reading closest to midnight, and complete 24-h days were kept (1,225 days).

#### Colás

The 5-min readings were downsampled to 15 min by taking every third reading (399 days).

### 4.3 Model

#### Encoder inputs

i. The last 96 glucose values, z-scored; (ii) the sine and cosine of the time of day and an observation mask; (iii) the personal profile: for each of the 192 past and future time slots, the mean of the readings at the same clock time on the previous 7 days, with the fraction of available days; (iv) the previous 7 days summarised as 168 hourly patches (mean, SD, change, minimum, maximum, observed fraction and time of day), with a learned lag embedding and padding mask. A causal Gaussian filter with a learned width (10–60 min) split the input into a slow state stream and a fast event stream, each embedded by a small network initialised to zero.

#### Encoder

Four pre-normalisation transformer layers (model dimension 128, 8 heads, feed-forward dimension 256).

#### Decoder

96 learned queries combined with time-of-day and future-profile features attend to the encoder output. A global noise vector (16 dimensions) and a local noise vector (4 dimensions per step) are added to the queries. The output is added to the last observed value and to a gated autoregressive shortcut on the last 24 readings (6 h), initialised by least squares.

#### Generation noise

During training the local noise was drawn independently at every step. At evaluation it was drawn at 25 hourly knots and linearly interpolated to the 96 steps (hourly-correlated noise), without changing the trained weights. The point forecast is the mean of 32 sampled trajectories.

### 4.4 Training

Each example was a random 24-h input window followed by a 24-h target; windows could start at any 15-min step with complete data. The loss combined (i) a Huber loss on the mean of 8 sampled trajectories, weighted at each horizon by the inverse of the last-value error so that all horizons contributed comparably; (ii) the energy score of the samples [18]; and (iii) amplitude terms: for each sample, the 1-Wasserstein distance between the sorted predicted and observed values of the day and an error on the 10 highest and lowest values. CGM-aware augmentation applied slow baseline wander (input and target), compression-like drops and disconnection gaps (input only), and removal of personal history. We used AdamW (learning rate 2 × 10^−4^, weight decay 10^−4^, two warm-up epochs followed by cosine decay), gradient clipping at 1, batch size 256 and mixed precision, for up to 60 epochs of 10^6^ windows with early stopping after 8 epochs without improvement of the validation loss. Three seeds were trained; all CGFM results are the mean of the three seeds’ forecasts unless stated otherwise.

### 4.5 Ablations and training variants

Each component was removed in turn from the full configuration, which included the JEPA auxiliary loss (hourly blocks of the input masked and the EMA encoder representation of the masked blocks predicted). Base had none of the components: deterministic decoder, Huber loss only, and no profile, long context, streams, augmentation or JEPA. All runs used the same split, number of updates per epoch, schedule and early-stopping rule. Data-size variants used a random 10% or 30% of the training persons. The midnight-only variant used only windows starting at 00:00 for training; validation used all origins. Level normalisation subtracted the person’s 7-day mean glucose from all glucose-valued inputs and added it back to the output [19]. For CGMacros-only training and fine-tuning, participants were split into five folds, and each participant’s forecasts came from the model for which that participant was in the test fold.

#### Hyperglycemia variants

In the log-glucose variant, every glucose-valued input *g* was mapped inside the model to (log *g −* log *m*)/(*s/m*), where *m* and *s* are the training mean and SD, which is close to the linear z-score near the mean and compresses high values (250 mg/dL: 3.6 instead of 5.8); the forecast was mapped back, so the loss and evaluation were unchanged. In the oversampling variant, training windows (48 h of input and target) with at least 10% of readings above 180 mg/dL were sampled eight times as often as other windows. Both variants used seed 1 of CGFM and were compared with that seed.

### 4.6 Comparators

#### Training-free, person-specific rules

The last value; the previous day at the same clock time; the mean of the previous 7 days at the same clock time (7-day profile); and an AR(8) model fitted by least squares to the person’s previous 7 days and iterated forward.

#### Japan-Fukui-trained ridge

A direct 96-output ridge regression trained on 300,000 origins of the Japan-Fukui training persons, with the last 6 h, the 24-h, 48-h and 7-day means, the 7-day SD, the previous day, the 7-day profile and the time of day as features; the regularisation strength was chosen on the validation persons.

#### Zero-shot time-series foundation models

Chronos-2 [7] and TimesFM-2.5 [9] received the previous 7 days (672 values) of glucose and no other input. Their median forecast was used.

### 4.7 Combination with simple personal rules

The combination was a weighted average of CGFM, AR(8) and the 7-day profile [20], with weights on a simplex grid with step 0.05 (231 candidate weight vectors) chosen separately for each horizon. For a forecast issued at time *t* for person *i*, horizon *h* used the weight vector *w* that minimised

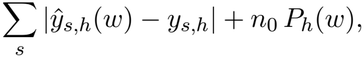

where the sum runs over person *i*’s earlier origins *s* whose target at horizon *h* had already been observed (*t_s_ ≤ t − h*). Weights were smoothed over horizons (running mean of five) and renormalised. Only past information is used, so the procedure can run prospectively. The prior *P_h_*(*w*) was fitted on the Japan-Fukui validation persons (20,000 origins, 278 persons): the validation MAE of *w* at horizon *h* plus the mean regret of the 25% of validation persons with the largest regret, where a person’s regret is their MAE under *w* minus their MAE under their own best weight (conditional value at risk [21]). The prior strength *n*_0_ was chosen from {10, 30, 100, 300} to minimise the worst MAE among nine overlapping validation subgroups (tertiles of mean glucose, CV and recording span), giving *n*_0_ = 30. Combinations with fixed validation weights, an average-MAE prior and weights fitted on the test set (upper bound) were evaluated as alternatives, and the same procedure was applied to the combination of CGFM with Chronos-2.

### 4.8 Forecast evaluation

Forecast origins required at least 48 h of preceding data and a complete 24-h target. In CGMacros, origins were placed every hour (7,197 origins from 45 participants); in the Japan-Fukui test set, a random sample of 15-min origins was used (51,999 origins from 315 persons). MAE was computed at each of the 96 horizons. For the stratified analysis, each person’s GMI was computed from the mean of their recording as 3.31 + 0.02392× mean glucose [2] and divided at the numerical thresholds of 5.7% and 6.5%; these GMI strata are not diagnostic categories.

### 4.9 Next-day metrics

Forecasts issued between 00:00 and 00:14 were used. On the observed day and on each forecast we computed mean glucose, SD (sample SD of the 96 readings), CV (100× SD / mean), TIR, TAR, TBR and GMI, following the definitions of the iglu package [22]. For CGFM, metrics were computed on each of 16 sampled trajectories per seed and averaged. Between-person *r* is the Pearson correlation across all days; within-person *r* is the correlation after subtracting each person’s mean of the observed and of the predicted metric. Trajectory roughness was the mean absolute change between consecutive 15-min values.

### 4.10 Embeddings and classification

Day embeddings were the mean of the 96 encoder outputs for the day, with the personal context built only from earlier days of the same recording, averaged per person. Further feature sets were the 11 standard CGM metrics of the observed days and 14 summaries of 16 sampled next days. The linear probe was a logistic regression on standardised features (L2 penalty, *C* = 0.1, balanced class weights), evaluated by stratified five-fold cross-validation repeated 10 times with out-of-fold predictions averaged. The multilayer-perceptron readout (300 epochs, early stopping, fixed seed) used the same folds for CGFM and CGMformer; CGMformer was run with its published weights on 15-min input after interpolation.

### 4.11 Statistical analysis

Confidence intervals and two-sided *p* values were obtained from 2,000 bootstrap resamples of persons (participants); differences between methods were computed on the same resamples. A horizon was called significant when the 95% CI of the difference excluded zero; no correction for multiple horizons was applied, and we report the number of significant horizons and the CI of the all-horizon difference. CGFM forecasts are the mean of three seeds; for classification, AUROC is the mean over seeds of the fold-averaged AUROC, with CIs from pooled out-of-fold predictions.

## Data and code availability

CGMacros, the Shanghai datasets and the Colás cohort are publicly available from their original publications [13–15]. The Japan-Fukui data are not publicly available because of participant privacy and the terms of consent. The code for preprocessing, model training, evaluation and figure generation is available at https://github.com/eiryo-kawakami/CGFM under the Apache License 2.0. Trained model weights are not distributed.

## Ethics declaration

The Japan-Fukui study was conducted in accordance with the Declaration of Helsinki and the Ethical Guidelines for Medical and Biological Research Involving Human Subjects in Japan, and was approved by the Ethics Committee of The PHAGE Inc., which includes external members (approval number R6-05; committee ID 23000166). All participants provided electronic informed consent before participation. The external cohorts are publicly available, de-identified datasets.

## Author contributions

EK conceived the study and designed the model and analyses (Conceptualization, Methodology). AM and EK designed the clinical protocol of the Japan-Fukui study (Methodology). ST, KI, KF and YK performed data curation (Data curation). EK and XZ implemented the software, performed the analyses, prepared the figures and tables and drafted the manuscript (Software, Formal analysis, Visualization, Writing – original draft). KC validated the analyses and their interpretation (Validation). All authors critically reviewed and revised the manuscript for important intellectual content and approved the final version (Writing – review & editing). EK is the guarantor of this work. Claude (Anthropic) was used to assist with code development and with drafting and editing the manuscript; all code, results and text were reviewed and verified by the authors, who take full responsibility for the content.

## Acknowledgements

We thank the participants of the Japan-Fukui study.

## Supplementary information

**Table S1:**
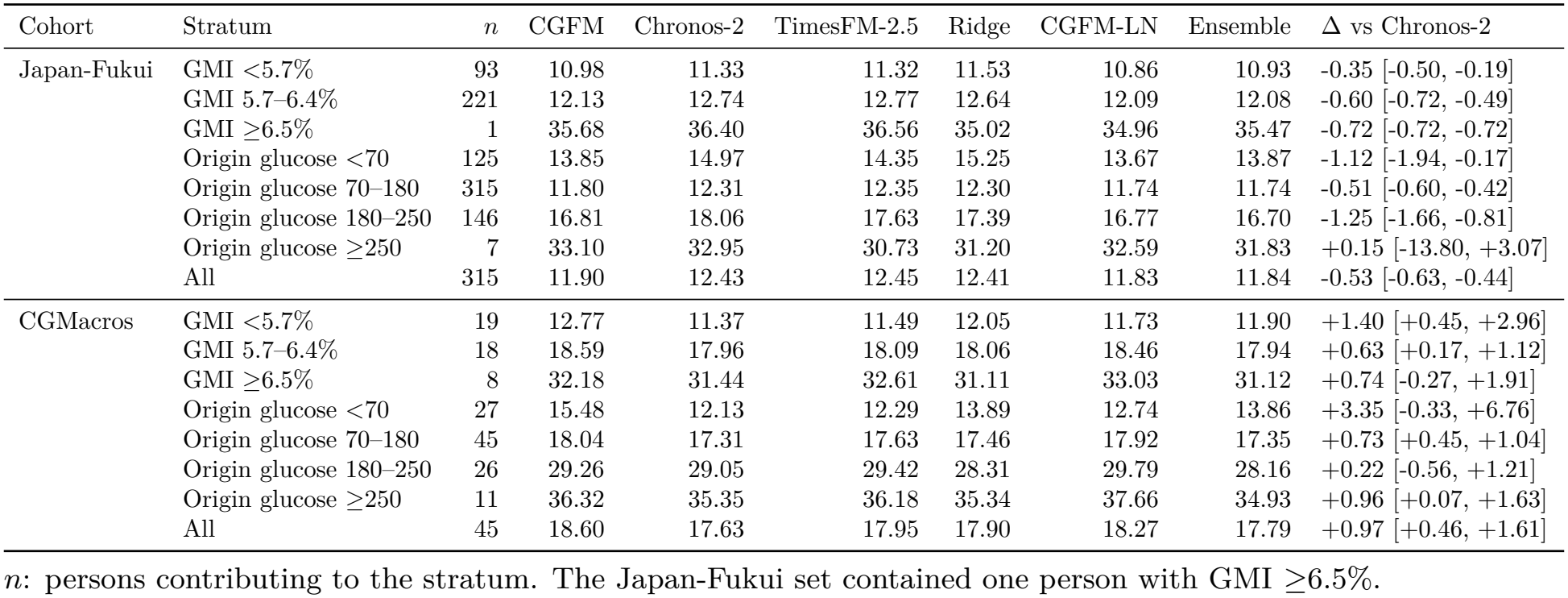
Forecast error by glycemic stratum. Mean absolute error (mg/dL) over all 96 horizons. Person strata use the glucose management indicator (GMI) computed from each person’s own recording, divided at the numerical thresholds of 5.7% and 6.5% (not diagnostic categories); origin strata use the glucose value at the forecast origin. Δ: CGFM minus Chronos-2 with 95% person-level bootstrap CI (positive, CGFM less accurate). CGFM-LN, CGFM with per-person level normalisation (three seeds); Ensemble, CGFM + AR(8) + 7-day profile.

**Table S2:** Attempts to improve transfer to hyperglycemia (single seed). Mean absolute error (mg/dL) over all horizons for CGFM and three variants trained with the same split, seed and schedule. Log-glucose space: glucose-valued inputs were log-transformed inside the model and forecasts transformed back. Oversampling: training windows with at least 10% of their 48-h span above 180 mg/dL (2.9% of windows) were sampled eight times as often (19% of training windows). Models were selected on the Japan-Fukui validation set only.

| Cohort | Stratum | *n* | CGFM (seed 1) | Log space | Oversampling | Both | Chronos-2 |
|---|---|---|---|---|---|---|---|
| Japan-Fukui | GMI <5.7% | 93 | 11.15 | 11.19 | 11.27 | 11.18 | 11.33 |
|  | GMI 5.7–6.4% | 221 | 12.38 | 12.37 | 12.54 | 12.59 | 12.74 |
|  | Origin glucose ≥250 | 7 | 33.53 | 34.67 | 30.83 | 31.44 | 32.95 |
|  | All | 315 | 12.12 | 12.13 | 12.27 | 12.28 | 12.43 |
| CGMacros | GMI <5.7% | 19 | 12.82 | 13.09 | 12.51 | 12.29 | 11.37 |
|  | GMI 5.7–6.4% | 18 | 18.77 | 18.86 | 19.10 | 19.54 | 17.96 |
|  | GMI ≥6.5% | 8 | 31.77 | 33.23 | 36.36 | 35.89 | 31.44 |
|  | Origin glucose ≥250 | 11 | 36.04 | 37.13 | 42.76 | 41.94 | 35.35 |
|  | All | 45 | 18.63 | 19.03 | 19.45 | 19.46 | 17.63 |

**Figure S1:**
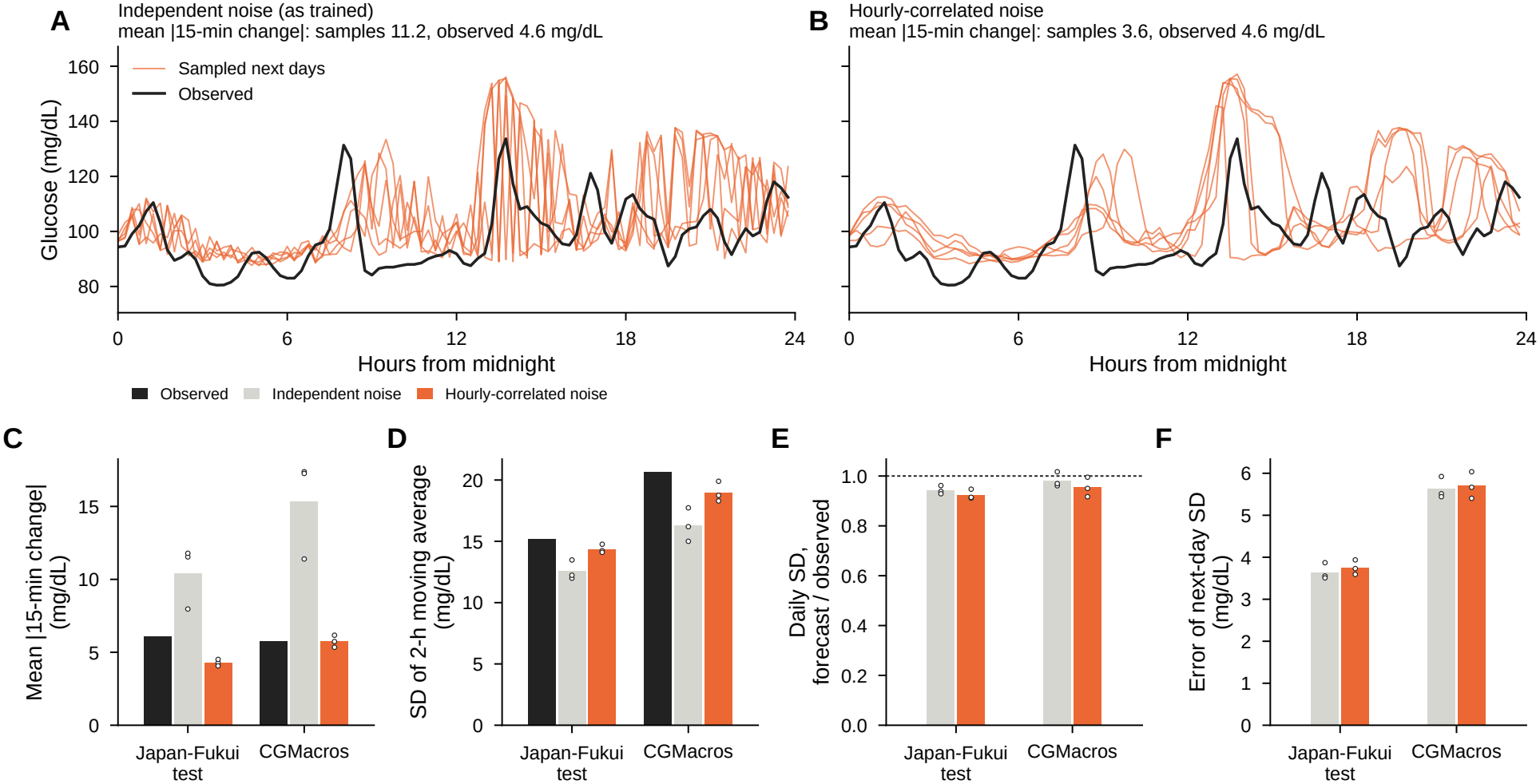
Realism of sampled trajectories with independent and hourly-correlated generation noise. (A, B) Sampled next days for one Japan-Fukui test day with noise drawn independently at every 15-min step, as in training (A), and with hourly-correlated noise (B). (C) Mean absolute 15-min change of single trajectories. (D) SD of the 2-h moving average. (E) Daily SD of trajectories relative to the observed day. (F) Error of the predicted daily SD. Dots show seeds.

